# Insomnia, Synucleinopathy Risk, and Orexin Antagonist Treatment

**DOI:** 10.64898/2026.12.07.26369854

**Authors:** Saeid Sadeghian, Kakit Cheung, Kenny Vetter, Katherine Ladner, Dongming Cai, Brendan P. Lucey, Bin Zhang, Michael Howell

## Abstract

**Importance:** Synucleinopathies, including Parkinson disease (PD), dementia with Lewy bodies (DLB), and rapid eye movement (REM) sleep behavior disorder (RBD), are characterized by alpha-synuclein aggregation. Sleep fragmentation and glymphatic dysfunction may accelerate this pathology. Dual orexin receptor antagonists (DORAs), including suvorexant, improve sleep consolidation; however, their potential to delay synucleinopathies remains unknown.

**Objective:** To determine whether DORA exposure is associated with a lower incidence and a delayed onset of a synucleinopathy diagnosis.

**Design:** Retrospective cohort study using a claims-based emulated clinical trial design and 1:1 propensity-score matching to compare DORA-exposed individuals with insomnia to matched active comparators receiving hypnotics.

**Setting:** Nationwide US insurance claims data from the IBM MarketScan Commercial and Medicare Supplemental databases, spanning 2013 to 2021.

**Participants:** Adults aged 45 to 120 years with continuous health plan enrollment and a confirmed diagnosis of insomnia. Using prescription claims, 11,087 suvorexant-exposed individuals were matched 1:1 to active comparators using propensity scores.

**Exposures:** Incident use of suvorexant (5-20 mg) compared with non-DORA traditional hypnotics (Z-drugs and benzodiazepines).

**Main Outcomes and Measures:** The primary outcome was the incidence of the synucleinopathy composite (PD, DLB, or RBD). Secondary outcomes included time to first recorded diagnosis and exposure-response associations by prescription frequency. Negative binomial and Cox regression models were used to estimate adjusted rate ratios (RRs) and hazard ratios (HRs).

**Results:** A total of 22,174 patients were included (mean age 58.6 years; 14,206 females [64.1%]). Synucleinopathy incidence was lower with suvorexant use than in the non-DORA group (0.96% vs 1.76%; HR, 0.53; 95% CI, 0.42-0.67; *P* < .001). This association was strongest in the 66-120-year age group (incidence 3.04% vs 6.02%; rate ratio 0.50). Prescription refills predicted delayed disease onset more accurately than cumulative medication dose.

**Conclusions and Relevance:** Suvorexant use was associated with a lower risk of the composite synucleinopathy outcome among adults with insomnia, driven predominantly by lower PD incidence. These findings suggest that orexin antagonism may influence neurodegenerative disease risk, perhaps by improving sleep consolidation and glymphatic clearance. Prospective trials in high-risk individuals are needed to assess causality.

**Key Points:** **Question:** Does treatment of insomnia with a dual orexin receptor antagonist (DORA) reduce the risk of developing synucleinopathies in adults with insomnia?

**Findings:** In this retrospective cohort study of individuals with continuous health plan enrollment (22,174 propensity-score-matched participants aged 45 to 120 years), the cumulative incidence of composite synucleinopathies was lower in the DORA-exposed group (0.96%) than in the non-exposed matched comparator group (1.76%).

**Meaning:** DORA use was associated with a reduced risk of synuclein-related disease, and interference with orexin signaling could be a disease-modifying target warranting validation in prospective randomized virtual clinical trials.

## Introduction

Synucleinopathies are a group of neurodegenerative disorders characterized by the misfolding and aggregation of alpha-synuclein in neurons and glial cells, including Parkinson disease (PD) and dementia with Lewy bodies (DLB). Rapid eye movement (REM) sleep behavior disorder (RBD) is an important prodromal synucleinopathy syndrome that often precedes PD or DLB.^1^

Fragmented, poor-quality sleep often occurs years to decades before the onset of a neurodegenerative syndrome.^2^ The difficulty falling or staying asleep in individuals with insomnia is associated with abnormal levels of amyloid, p-tau, and alpha-synuclein biomarkers, and sleep disruption exacerbates neurodegenerative pathology.^2^ These observations motivate investigation into whether treating sleep fragmentation can alter neurodegenerative disease risk.^3^

Complementary mechanisms, including altered production and release, impaired clearance, and excessive orexin activity, have been proposed to link sleep disorders to neurodegenerative pathology. Impaired glymphatic clearance during disrupted sleep may contribute to pathological protein accumulation.^4^ Orexin, a wake-promoting neuropeptide, has been implicated in regulating amyloid β and hyperphosphorylated tau (p-Tau), central features of Alzheimer’s disease (AD) pathology.^5,6^

Large population studies have shown that traditional hypnotics, such as benzodiazepines and Z-drugs (e.g., zolpidem, eszopiclone, zaleplon), are associated with an increased risk of dementia.^7^ Unlike traditional hypnotics, which increase gamma-aminobutyric acid (GABA) activity, dual orexin receptor antagonists (DORAs), including suvorexant, lemborexant, and daridorexant, promote sleep by suppressing orexin-mediated arousal rather than enhancing GABA signaling.^8^ DORAs increase total sleep time while preserving physiological sleep architecture,^9^ which may help maintain glymphatic function.^4^ Previous investigations have reported effects of orexin antagonism on tau pathology and neurodegeneration in a mouse model of tauopathy,^10^ and on amyloid-β concentrations and tau phosphorylation in a human biomarker study.^11^ Emerging evidence indicates a similar potential in synucleinopathies, where orexin signaling modulates dopaminergic vulnerability and sleep architecture is integral to disease progression.^12^ However, whether orexin blockade with DORAs has neuroprotective effects against PD, DLB, or progression of prodromal syndromes such as RBD remains uncertain.

To address this gap, we conducted a virtual clinical trial of suvorexant using MarketScan administrative claims data, an approach previously validated to emulate target trials in neurological diseases.^13^ Suvorexant was the only DORA studied because it was available during the study period. We hypothesized that exposure to a DORA would be associated with a lower incidence and a delayed onset of synucleinopathy outcomes, including RBD, PD, and DLB, compared with propensity-matched insomnia patients unexposed to this drug class.

## Methods

### Study Design and Data Sources

This retrospective, new-user, active-comparator cohort study emulated the target clinical trial to examine the association between DORA exposure and the incidence of synucleinopathies and to replicate the trial. The study was reported according to the Strengthening the Reporting of Observational Studies in Epidemiology (STROBE) reporting guidelines.^14^ Data were obtained from the IBM MarketScan Commercial Claims and Encounters and Medicare Supplemental databases (2013–2021) (eMethods in Supplement). These databases consist of commercially available, deidentified data that comply with the Health Insurance Portability and Accountability Act (HIPAA) Privacy Rule. Therefore, this study was not considered research involving human participants under applicable regulations and did not require Institutional Review Board approval or informed consent.

### Participants and Eligibility

We studied adults aged 45 to 120 years with a recorded diagnosis of insomnia; detailed diagnostic coding procedures are provided in the eMethods in Supplement 1. The exposure cohort comprised incident users of the DORA suvorexant (5-20 mg) with no recorded prior suvorexant exposure during the baseline period, identified using National Drug Codes (eTable 1). The active-comparator cohort included patients with insomnia newly treated with traditional, non-DORA hypnotics, limited to Z-drugs and benzodiazepines approved for insomnia (eTables 2 and 3). Notably, 85% of patients in the DORA cohort had previously been exposed to traditional hypnotics. Therefore, the definition of a "new user" was limited to exposure to suvorexant and not to all forms of hypnotic treatment. Patients who initiated DORA without a preexisting diagnosis of insomnia were excluded, as were those with off-label prescriptions for other psychiatric or sleep conditions. To reduce protopathic and socioeconomic bias and to focus on patients enrolled in the health plan, we excluded those with fewer than 6 months (180 days) of continuous enrollment before the index date. In addition, patients with a diagnosis of a synucleinopathy (RBD, PD, or DLB) or of AD and related dementias (ADRD) during the baseline period were excluded from the analysis.

### Definitions and Outcomes

To avoid immortal-time bias and ensure comparable follow-up, we assigned comparators an imputed pseudo-index date (eMethods in Supplement 1). A minimum 6-month washout period before the index date was used to ensure patients were free of exclusionary neurodegenerative diagnoses and had continuous health plan coverage. This period established a 6-month suvorexant-free baseline and maintained a new-user design for the target intervention. The primary outcome was the first incident of a specified synucleinopathy composite endpoint, defined as the first recorded diagnosis of RBD, PD, or DLB using an ICD-9 or ICD-10 code. These conditions were combined into a single composite endpoint because PD and DLB share a common pathophysiology related to alpha-synuclein aggregation, and RBD is a prodromal synucleinopathy syndrome.^1^ Onset delay was defined as the number of days from the index (or pseudo-index) date to the first reported outcome. Patients who did not experience an outcome were censored at the end of their medical coverage.

### Propensity Score Matching

We applied high-dimensional propensity score matching to adjust for baseline characteristics and minimize confounding by indication. DORA-exposed patients were matched 1:1 with active comparators on age, sex, amount of medical coverage, and a detailed baseline medical history of comorbid conditions. We mapped baseline ICD codes to disease phenotypes (PheCodes) using PheMap, a multi-resource knowledge base for high-throughput phenotyping in electronic health records.^15^ These hierarchical PheCodes were grouped into 17 high-level clinical domains (e.g., endocrine/metabolic, mental disorders, circulatory system, and musculoskeletal) to construct a comprehensive "PheCode vector" consisting of the 17 grouped clinical domains for high-dimensional propensity score matching. Because obstructive sleep apnea (OSA) may be an independent risk factor for neurodegeneration and a primary driver of sleep fragmentation, we explicitly included OSA ICD codes in this baseline comorbidity profile to isolate it as a focused clinical variable. To ensure optimal covariate balance within specific subpopulations, we performed propensity score matching independently for the whole cohort (ages 45-120) and recalculated it separately for each age- and sex-stratified sub-analysis (eMethods in Supplement 1).

### Matching and Statistical Analysis

The number of study patients was determined by the number of MarketScan database patients who met the eligibility criteria. Because we used fixed retrospective data, we did not perform an a priori power calculation. We assessed cumulative incidence outcomes in the matched groups using chi-square tests. We plotted time-to-event data using Kaplan-Meier survival curves and compared outcomes between groups using the log-rank test. We used Cox proportional hazards regression models to estimate hazard ratios (HRs) and 95% confidence intervals (CIs) for the instantaneous risk of the composite and individual outcomes. To evaluate the exposure-response association, we used negative binomial regression models, with onset delay (days) as the dependent variable and pre-onset prescription count as the independent variable. This method estimates relative risk (RR) and the difference in onset delay (days) between groups with different prescription frequencies. Age was used as a continuous variable for matching and as a categorical variable (45-55 years, 56-65 years, 66-120 years) for stratified subgroup and sensitivity analyses. Treatment persistence and exposure intensity were assessed based on the total number of prescription fills and the cumulative milligram dosage, respectively. Race and ethnicity data are not collected in MarketScan. Data management and statistical analyses were carried out using SAS software, version 9.4, with a 2-sided *P* < .05.

### Role of the funding source

The funding sources had no role in study design, data collection, data analysis, data interpretation, report writing, or the decision to submit the manuscript for publication.

## Results

### Participants and Baseline Characteristics

The matched cohort included 22,174 patients (11,087 per group; Figure 1). The two groups had similar average demographic and clinical characteristics, with absolute standardized mean differences of less than 0.1 across all covariates (Table 1). Baseline OSA was well balanced between the suvorexant (n = 4,216 [38.0%]) and non-DORA comparator groups (n = 3,732 [33.7%]; SMD = .091). The cohort was predominantly female (64.1%), and the median follow-up time was 763 days (interquartile range, 313-1382 days). Among suvorexant-exposed patients, 89% had prescription claims for other hypnotics, 85% before suvorexant initiation, and 60% both before and after initiation (eMethods in Supplement 1).

**Figure 1.**
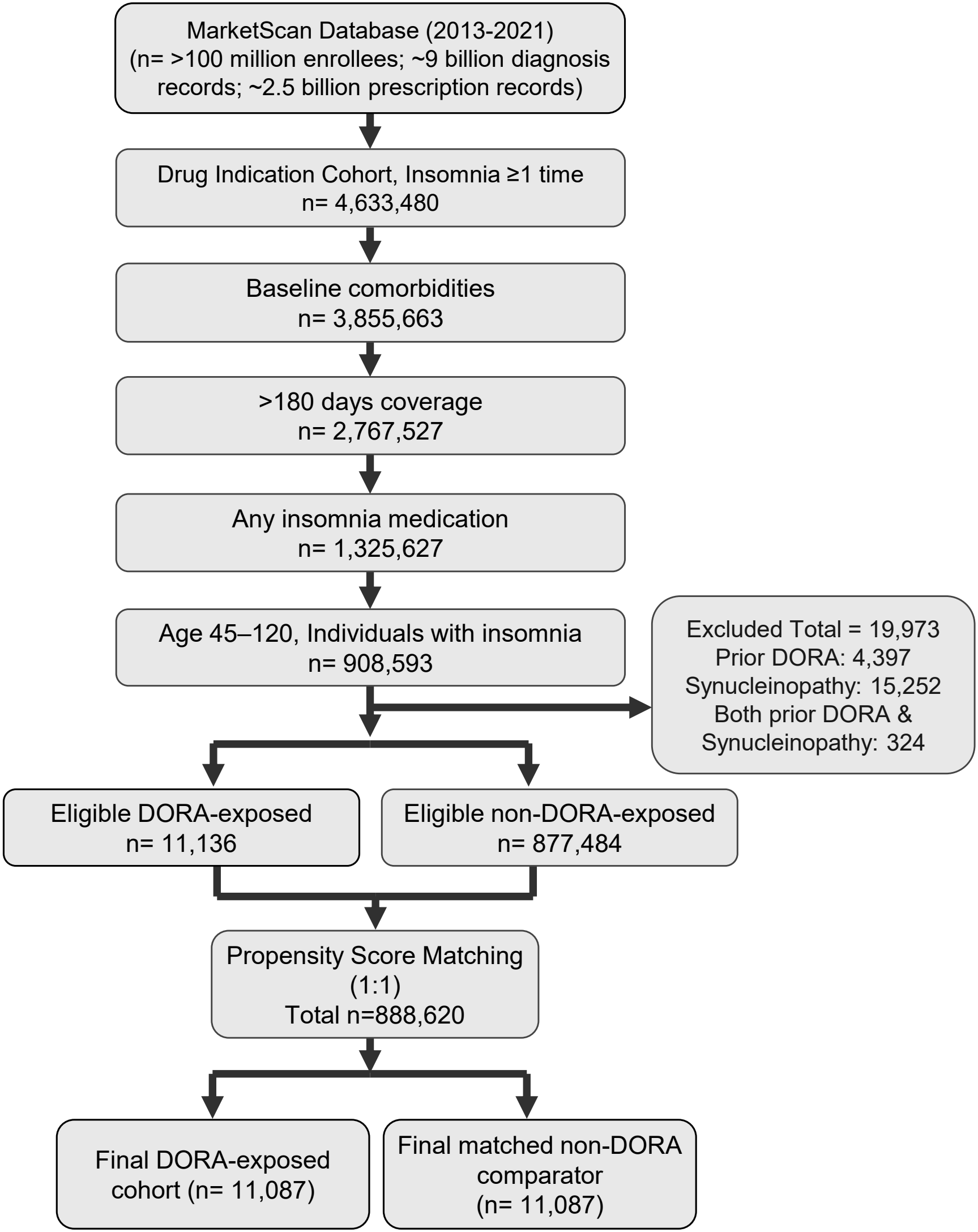
Cohort Selection Flow Diagram. The study flow diagram shows how the cohort was selected from the IBM MarketScan database. Individuals with at least one insomnia diagnosis were screened for baseline comorbidity information, continuous health plan enrollment for at least 180 days, use of insomnia medication, and ages 45 to 120 years. Those with prior DORA exposure or a prior synucleinopathy diagnosis were excluded, and DORA-treated and non-DORA comparators were matched 1:1 using propensity score matching for synucleinopathy outcomes. Abbreviations: DORA, dual orexin receptor antagonist.

**Table 1.** Baseline Demographics and Clinical Characteristics of the Propensity Score-Matched Cohorts. Abbreviations: DORA, dual orexin receptor antagonist; SD, standard deviation; SMD, standardized mean difference. Comorbidities were defined using PheCode groupings from the claim history before the index date. SMDs < |0.1| are considered balanced.

| **Characteristic** | **DORA-Exposed (N=11,087)** | **Matched Comparators (N=11,087)** | **SMD** |
|---|---|---|---|
| **Age at Index, Mean (SD)** | 58.24 (8.88) | 58.92 (9.48) | -0.06 |
| **Sex** |  |  |  |
| **Female** | 7,103 | 7,103 |  |
| **Male** | 3,984 | 3,984 |  |
| **Comorbidities** |  |  | **SMD** |
| Infectious Disease | 319 (2.9%) | 367 (3.3%) | 0.03 |
| Neoplasms | 3,646 (32.9%) | 3,445 (31.1%) | 0.04 |
| Endocrine/Metabolic Disease | 8,327 (75.1%) | 8,129 (73.3%) | 0.04 |
| Hematopoietic Disease | 1,811 (16.3%) | 1,792 (16.2%) | 0.01 |
| Mental Disorders | 6,896 (62.2%) | 6,820 (61.5%) | 0.01 |
| Other Neurological Disorders | 5,225 (47.1%) | 5,012 (45.2%) | 0.04 |
| Sense Organs Disease | 1,880 (17.0%) | 1,948 (17.6%) | 0.02 |
| Circulatory System Disease | 7,160 (64.6%) | 7,253 (65.4%) | 0.02 |
| Respiratory System Disorders | 7,736 (69.8%) | 7,699 (69.4%) | 0.01 |
| Digestive System Disorders | 4,885 (44.1%) | 4,844 (43.7%) | 0.01 |
| Genitourinary System Disease | 3,795 (34.2%) | 3,786 (34.1%) | 0.00 |
| Dermatological Disorders | 3,080 (27.8%) | 3,014 (27.2%) | 0·01 |
| Musculoskeletal Disease | 6,589 (59.4%) | 6,522 (58.8%) | 0.01 |
| Congenital Disorders | 0 (0.0%) | 0 (0.0%) | — |
| Symptoms | 0 (0.0%) | 0 (0.0%) | — |
| Injuries and Poisonings | 8,894 (80.2%) | 8,808 (79.4%) | 0.02 |
| Not available conditions | 730 (6.6%) | 705 (6.4%) | 0.01 |
| **Logit Propensity Score** | 0.00 | 0.75 | 0.00 |

### Primary Composite Outcome

The composite synucleinopathy outcome occurred in 106 of 11,087 suvorexant-exposed patients (0.96%) and 195 of 11,087 active comparators (1.76%; eTable 4). Time-to-event analysis showed a statistically significant separation in disease-free survival between the DORA-exposed and non-exposed groups, favoring the DORA-exposed group (HR, 0.53; 95% CI, 0.42-0.67; *P* < .001) (Figure 2A).

**Figure 2.**
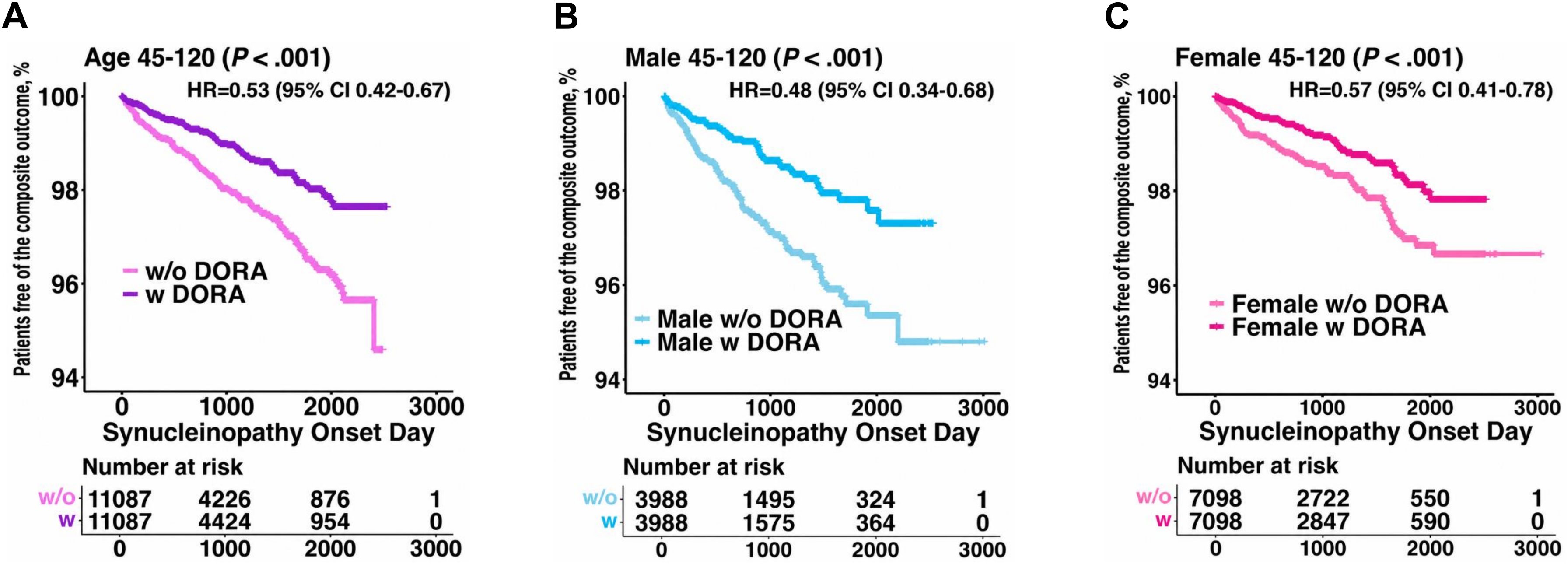
Kaplan-Meier Estimates of Disease-Free Survival for Composite Synucleinopathy Outcomes. **A.** This Kaplan-Meier plot shows disease-free survival over time for the composite primary outcome (REM sleep Behavior Disorder, Parkinson disease, or dementia with Lewy bodies) in the Suvorexant-exposed group (Deep Purple line) and the propensity score-matched non-Suvorexant comparator group (Light Purple line). For the treatment group (Deep Purple), the index date is the date of the first Suvorexant prescription. For the control group (Light Purple), the index date is the same as for the treatment group. The curves show a statistically significant difference in disease-free survival (*P* < .001). Disease-free survival was higher among patients exposed to suvorexant than among those exposed to active comparators. **B.** This Kaplan-Meier plot shows disease-free survival over time for the composite primary outcome in the Male Suvorexant-exposed group (Deep Blue line) and the propensity score-matched non-Suvorexant comparator group (Light Blue line). For the treatment group (Deep Blue), the index date is the date of the first Suvorexant prescription. For the control group (Light Blue), the index date is the same as that of the treatment group. The curves show a statistically significant difference in disease-free survival (*P* = .001). Disease-free survival was higher among patients exposed to suvorexant than among those exposed to active comparators. **C.** This Kaplan-Meier plot shows disease-free survival over time for the composite primary outcome in the female Suvorexant-exposed group (Deep Pink line) and the propensity score-matched non-Suvorexant comparator group (Light Pink line). For the treatment group (Deep Pink), the index date is the date of the first Suvorexant prescription. For the control group (Light Pink), the index date is the same as that of the treatment group. The curves show a statistically significant difference in disease-free survival (p < .001). Disease-free survival was higher among participants exposed to Suvorexant than among active comparators. Abbreviations: DORA, dual orexin receptor antagonist; w, with; w/o, without

### Age and Sex Stratification

The association between suvorexant exposure and the composite outcome varied by age. The association was weakest in the youngest age group (45-55 years), with an HR of 1.01, and strongest in the oldest age group (66-120 years), with an HR of 0.49 (Table 2). There were no sex-by-exposure interactions (*P* > .05 for all sex-by-exposure comparisons), and the association between DORA exposure and incident synucleinopathy was similar by sex (eTable 5). Survival analyses across all age groups also confirmed this association in males (Figure 2B; eFigure 1) and females (Figure 2C; eFigure 2). Additionally, when disease-free survival was compared directly between DORA-exposed males and females, no significant differences were observed for the composite outcome (*P* = .11; Figure 3A) or for any major individual phenotypes such as PD (*P* = .29) or RBD (*P* = .12), indicating that onset delays were similar in women and men (eFigure 3).

**Figure 3.**
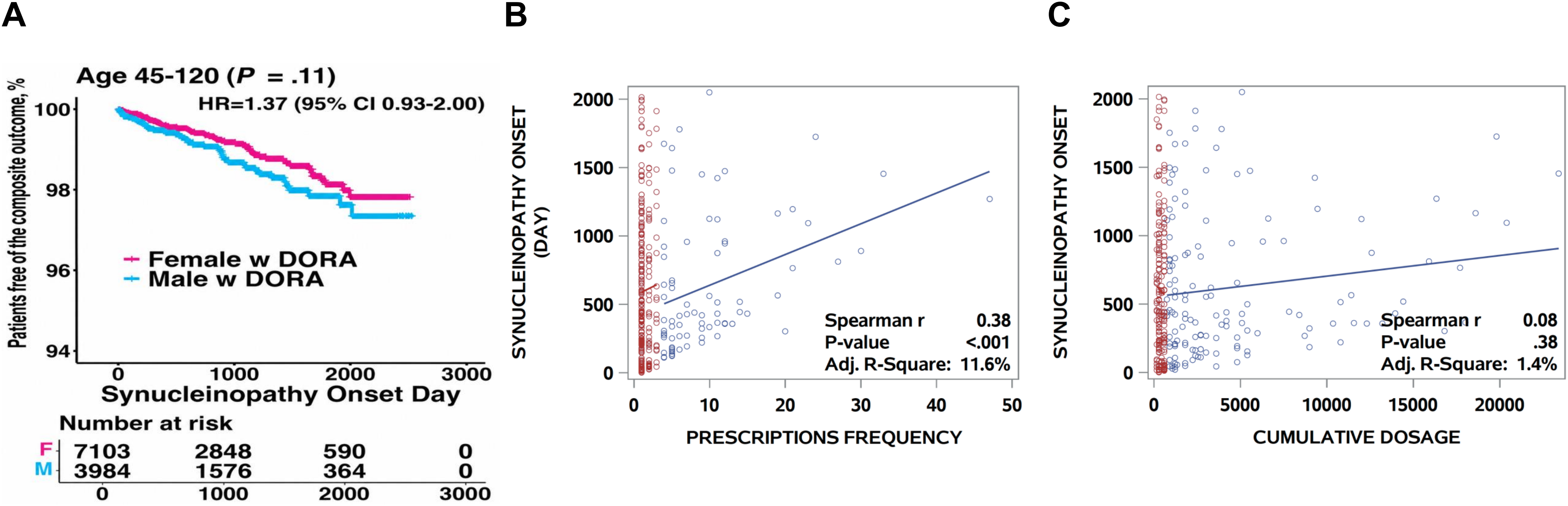
Sex-based comparison of composite synucleinopathy-free survival and exploratory associations of suvorexant Prescription Exposure with time to diagnosis. **A.** This Kaplan-Meier plot compares disease-free survival for the composite primary outcome over time between the Female Suvorexant-exposed group (Deep Pink line) and the Male Suvorexant-exposed group (Deep Blue line). Although the female group (Deep Pink) has a later onset than the male group (Deep Blue), the difference is not statistically significant, indicating that both groups show a similar association with DORA exposure. **B.** Association between Suvorexant prescription frequency and onset delay. The scatter plot and regression line indicate that more frequent treatment is associated with a longer interval to clinical diagnosis. Low prescription frequency (1-3) has little effect on onset delay and is therefore excluded from the regression analysis. **C.** Relationship between total cumulative DORA strength (mg) and onset delay. A low Adjusted R-Square was observed, indicating that dosage intensity is not correlated with the protective association. Low dosage (less than or equal to 600 mg) had little effect on onset delay and was therefore excluded from the regression analysis. Abbreviations: DORA, dual orexin receptor antagonist; w, with; w/o, without

**Table 2.** Cumulative incidence and relative and hazard ratios by age and sex. This table presents cumulative incidence and risk estimates for the composite synucleinopathy outcome (RBD, PD, and DLB), stratified by age group and sex. Relative risk (RR) compares the probability of the outcome in the suvorexant group with that in the active comparator group. Key statistics include Chi-square (χ²) results, p-values, and HR for the treatment effect, along with interaction analyses assessing effect modification by sex. Abbreviations: DORA, dual orexin receptor antagonist; HR, hazard ratio; RR, relative risk; χ², Chi-square test statistic. Note: Because propensity score matching was calculated separately for each age- and sex-stratum to maximize covariate balance, the sum of the stratified sub-cohorts differs slightly from that of the overall matched cohort.

| **Sex** | **Age Group, y** | **Participants per Group, n** | **Incidence, non-DORA, n (%)** | **Incidence, DORA, n (%)** | **RR** | **Risk Reduction, %** | **Key statistics of the DORA exposure association** | **Key statistics of female sex association** |
|---|---|---|---|---|---|---|---|---|
| **Both** | 45-55 | 5616 vs<br>5616 | 25 (0.45) | 26 (0.46) | 1.04 | 4 ↑ | χ<sup>2</sup> = 0.002;<br>*P* = .96;<br>HR = 1.01 | χ<sup>2</sup> = 0.07;<br>*P* = .79;<br>HR = 1.12 |
| **Both** | 56-65 | 4,080 vs 4,080 | 54 (1.32) | 39 (0.96) | 0.72 | 28 ↓ | χ<sup>2</sup> = 3.15;<br>*P* = .08;<br>HR = 0.69 | χ<sup>2</sup> = 1.71;<br>*P* = .19;<br>HR = 0.65 |
| **Both** | 66-120 | 1,413 vs 1,413 | 85 (6.02) | 43 (3.04) | 0.50 | 50 ↓ | χ<sup>2</sup>=14.50;<br>*P* < .001;<br>HR=0.49 | χ<sup>2</sup> = 1.15;<br>*P* = .28;<br>HR = 0.72 |
| **Both** | 45-120 | 11,087 vs 11,087 | 195 (1.76) | 106 (0.96) | 0.54 | 46 ↓ | χ<sup>2</sup> = 28.27;<br>*P* < .001;<br>HR = 0.53 | χ<sup>2</sup> = 2.53;<br>*P* = .11;<br>HR = 0.73 |
| **Male** | 45-55 | 1,848 vs 1,848 | 14 (0.76) | 8 (0.43) | 0.56 | 44 ↓ | χ<sup>2</sup> = 1.77;<br>*P* = .18;<br>HR = 0.55 | N/A |
| **Male** | 56-65 | 1,570 vs 1,570 | 27 (1.72) | 19 (1.21) | 0.70 | 30 ↓ | χ<sup>2</sup>=1.68;<br>*P*= .19;<br>HR=0.68 | N/A |
| **Male** | 66-120 | 580 vs<br>580 | 48 (8.28) | 21 (3.62) | 0.44 | 56 ↓ | χ<sup>2</sup> = 10.01<br>*P* = .002;<br>HR = 0.44 | N/A |
| **Female** | 45–55 | 3,768 vs 3,768 | 14 (0.37) | 18 (0.48) | 1.30 | 30 ↑ | χ<sup>2</sup> = 0.39;<br>*P* = .53;<br>HR = 1.03 | N/A |
| **Female** | 56-65 | 2,508 vs 2,508 | 28 (1.12) | 20 (0.8) | 0.71 | 29 ↓ | χ<sup>2</sup> = 1.74;<br>*P* = .19;<br>HR = 0.68 | N/A |
| **Female** | 66-120 | 832 vs<br>832 | 67 (8.05) | 22 (2.64) | 0.32 | 68 ↓ | χ<sup>2</sup> = 22.38<br>*P* < .001;<br>HR = 0.31 | N/A |

### Individual Synucleinopathy Outcomes

Among individual phenotypes, PD contributed most to the composite outcome and had a significantly lower incidence in the DORA group than in the active comparator group (0.78% vs 1.37%; *P* < .001) (eTable 6). Incidence was also lower, with a significant delay in PD onset (HR, 0.49 [95% CI, 0.38-0.62]) (eFigure 4). RBD showed a similar association in incidence (eTable 6) and in delayed onset (eFigure 4), though neither was statistically significant. DLB showed no significant difference in incidence, as expected, with only 18 cases during the study period (eTable 6).

### Exploratory Exposure-Response Associations and Treatment Persistence

To analyze exposure-response effects, we assessed treatment persistence (prescription fill frequency) and absolute pharmacologic dose (cumulative milligram dose), both of which were highly right-skewed (eFigure 5). Because most of the cohort filled fewer than three prescriptions, scatter plot analyses focused on patients with 4 or more prescriptions and cumulative doses exceeding 700 mg, as visual inspection showed that lower utilization did not predict onset delay. Because patients with longer intervals before onset had more opportunity to accumulate refills, we also examined prescription fill frequency in relation to onset delay; the scatter plot showed that patients with longer onset delays had higher prescription counts (Figure 3B). Note that 1-3 refills accounted for 76.58% of all prescriptions, and cumulative doses of 600 mg or less represented 58.01% of all prescriptions. Phenotype-specific modeling showed that higher prescription fill counts were associated with delayed PD onset, with similar but statistically nonsignificant trends for RBD and DLB (eTable 7). Overall, cumulative milligram dose exceeding 700 mg was not associated with the composite outcome (Figure 3C), but visual assessments across individual phenotypes showed that fill frequency was associated with delayed onset (eFigure 6).

## Discussion

This large-scale, observational, retrospective cohort analysis, designed to emulate an active-comparator target clinical trial, showed that DORA suvorexant was associated with a significantly lower risk of the composite outcome of RBD, PD, or DLB, driven predominantly by PD compared with exposure to a non-DORA hypnotic. Our analysis of 22,174 propensity-score-matched patients aged 45 to 120 demonstrated that DORA exposure was associated with a 47% reduction in the instantaneous risk of developing a composite synucleinopathy (HR, 0.53; 95% CI, 0.42-0.67; *P* < .001) compared with matched patients with insomnia receiving other sedatives. The observed outcome proportions differed by 0.80 percentage points. Importantly, patients with continuous health plans were included to minimize the effect of socioeconomic and health care access bias. To our knowledge, this is among the first real-world studies to provide evidence that targeting the orexin system may have disease-modifying potential in alpha-synuclein-mediated neurodegeneration. It is projected that, unless neuroprotective therapies are developed, 25 million people will develop PD by 2050.^16^ Additionally, 150 million people will develop a neurodegenerative dementia worldwide, with DLB representing approximately 10% of cases.^16^ So far, no disease-modifying therapies have been established for these disorders.

Delaying the onset of symptomatic disease may also reduce the number of patients with synucleinopathies. For example, an intervention that delayed the onset of AD by 5 years is projected to result in a 57% reduction in the number of patients with dementia due to AD.^17^ Our data show that patients treated with suvorexant are less likely to be diagnosed with a synuclein disorder than non-DORA-treated patients up to 2000 days (5.48 years).

Our results support an emerging body of literature suggesting that targeted interventions to optimize sleep may offer a novel avenue for neuroprotection across diverse neurodegenerative diseases. The neurotransmitter orexin is a central regulator of wakefulness, and orexin signaling and the sleep-wake cycle have been implicated in amyloid-beta and tau regulation.^18,19^ The glymphatic system, which clears metabolic waste from the interstitial space, is most active during deep, non-fragmented sleep.^20^ While previous human studies have shown that suvorexant acutely decreases tau phosphorylation and cerebrospinal fluid amyloid-beta concentrations,^11^ the present association supports further investigation of whether these mechanisms could delay the clinical onset of synuclein-related disorders.

Our findings contrast with prior studies of conventional sedative-hypnotics, including benzodiazepines and Z-drugs (e.g., zolpidem and eszopiclone), which have been linked to an increased risk of dementia, particularly among older adults.^21^ Mechanistically, these agents suppress slow-wave NREM sleep and may impair norepinephrine-mediated vasomotion, a key driver of glymphatic fluid transport.^4^ The association between traditional sedatives and dementia may partially reflect reverse causality, in which prodromal neurodegenerative symptoms lead to treatment with these medications.^22^ If so, our findings suggest that DORA exposure is associated with a delay in the onset of symptomatic disease compared with non-DORA sleep drugs.

Other hypnotic use was also prevalent in patients exposed to suvorexant (89%), with 60% who were using other hypnotics before and after initiating suvorexant. This study found that the observed association was not entirely due to avoidance of traditional hypnotics but may have been confounded by differences in exposure to hypnotics. A strong inverse association was observed in patients aged 66-120 years (HR, 0.49).

Orexin pharmacology provides a biological rationale for further investigation. DORAs increase total sleep time and preserve sleep architecture, which is hypothesized to support efficient glymphatic waste removal rather than increasing general GABAergic inhibition.^23^ Orexin inhibition was also found to reduce markers of neuroinflammation and oxidative stress (such as BMAL1/NLRP3 inflammasome activation) in preclinical models, which could help explain the reduction in cellular damage observed with pathological hyperarousal and sleep disruption.^24^ In our observational analysis, prescription fill frequency predicted delayed disease onset more strongly than cumulative milligram dose.

Isolated RBD is a strong clinical prodrome of α-synucleinopathies, with long-term phenoconversion rates to PD or DLB approaching 80%.^25^ The association between suvorexant use and reduced disease risk in the overall cohort suggests that orexin blockade could influence disease timing during the preclinical and prodromal stages. However, this study excluded patients with baseline RBD and therefore did not assess progression from established RBD to PD or DLB. These findings warrant further investigation into whether orexin antagonism delays this progression. The North American Prodromal Synucleinopathy (NAPS) Consortium has a well-characterized longitudinal cohort of more than 500 participants with isolated RBD and has developed the Prodromal Synucleinopathy Rating Scale,^26^ providing a foundation for assessing clinical change in future trials.

One important feature of this study is the use of a "virtual clinical trial" framework applied to a large-scale dataset. However, without a placebo control, we cannot determine whether the observed association reflects a protective effect of suvorexant, an increased risk associated with comparator medications, or both. Using a new-user design, a stringent 6-month washout period, and a high-dimensional propensity score matching (Phecodes) approach, we attempted to address common biases, including immortal-time bias, socioeconomic status, and confounding by indication.^27,28^ However, limitations remain. First, we conducted an observational study using administrative claims to report associations, not causality. Unmeasured confounding (e.g., APOE genotype or lifestyle factors) may still pose a risk. Second, we identified outcomes using ICD codes. The ICD diagnosis of ’REM sleep behavior disorder’ in claims data may reflect a heterogeneous mix of RBD and other parasomnias. However, its robust clustering with PD and DLB supports its validity as a proxy for prodromal synucleinopathy.^29^ Our matching on comprehensive medical history attempted to control for "healthy user" bias, differential diagnostic ascertainment, or informative loss of insurance coverage. The commercially insured and Medicare supplemental population also limits generalizability. Accordingly, we strongly urge prospective clinical trials to evaluate whether DORAs have a disease-modifying effect in disorders characterized by synuclein pathology.

These findings have two key implications. First, they suggest that DORA use in older adults may be associated with effects beyond insomnia symptom suppression. Second, our findings highlight the orexin-sleep-glymphatic axis as a potential target for developing disease-modifying therapies across a diverse group of neurodegenerative disorders. Trials in well-characterized high-risk populations, including appropriately selected patients with iRBD, could assess clinical progression alongside biomarkers. Comparator selection should reflect the clinical question and distinguish insomnia treatment from neurodegenerative disease modification.

## Conclusions

This study provides large-scale epidemiological evidence that suvorexant use is associated with a reduced risk of the composite synucleinopathy outcome, driven predominantly by Parkinson disease. The strongest association was observed among those aged 66 years or older, supporting the importance of screening for and treating insomnia in the elderly. The observed association raises the possibility of a neuroprotective effect, which requires prospective confirmation. These results suggest an immediate need for randomized clinical trials to determine whether DORAs are disease-modifying, particularly for individuals at high risk of synucleinopathies.

## Contributors

SS and KC contributed equally as co-first authors, and BZ and MH contributed equally as co-senior authors. Concept and Design: SS, KC, BZ, and MH. Acquisition, Analysis, or Interpretation of Data: KC, BZ, MH, SS, DC, and BL. Statistical Analysis: KC, BZ, and KL. Drafting of the Manuscript: SS, MH, BL, DM. Critical Review of the Manuscript for Important Intellectual Content: SS, MH, BZ, KC, DC, BL, KV, and KL. Obtained Funding: SS, MH, BZ, KC, KV, DC. Administrative, Technical, or Material Support: KC and BZ. Supervision: MH and BZ. Data Access and Verification: KC and BZ directly accessed and verified the underlying data within their respective authorized data environments. All authors reviewed and approved the final manuscript and agree to be accountable for all aspects of the work.

## Conflict of Interest Disclosures

None.

## Funding/Support

MH and SS received support from National Institutes of Health (NIH) grant 4RF1AG075101-03. Additional NIH funding came from grants R01AG074010 and R01AG068030 (BZ and DC), U01AG046170 (BZ), and R01AG095513 (KC and BZ). KV received support from NIH grants T32TR004385, T32TR004376, and UM1TR004405. DC also received support from the University of Minnesota Dean’s Commitment Fund.

## Role of the Funder/Sponsor

The funding sources had no role in study design, data collection, data analysis, data interpretation, report writing, or the decision to submit the manuscript for publication.

## Data Sharing Statement

The data analyzed in this study came from the proprietary IBM MarketScan databases and are securely maintained in SAS format on the Minerva supercomputer at the Icahn School of Medicine at Mount Sinai. Because commercial licensing agreements govern access to the MarketScan databases, the authors cannot distribute the underlying participant-level claims data or the proprietary data dictionary. Investigators seeking access to the original MarketScan data must obtain their own license from Merative (formerly IBM Watson Health). Aggregate analytical results and the data used to generate the Kaplan-Meier survival curves (provided as CSV files for R) will be available for sharing. The study protocol, statistical analysis plan, and study-specific diagnostic/phenotype (PheCode) mapping codes will also be provided. These materials will be available upon publication and retained for 10 years thereafter upon reasonable request by contacting the corresponding authors (BZ and MH).

## Additional information

During manuscript preparation (November 2025 to October 2026), the authors used ChatGPT (GPT-6; OpenAI) to assist with manuscript drafting and language refinement after completing the data analyses, and to identify potential inconsistencies with JAMA Network editorial and formatting guidelines. All AI-assisted content was critically reviewed, verified, and edited by the authors, who take full responsibility for the accuracy and integrity of the manuscript.

## Notes

### Competing Interest Statement

The authors have declared no competing interest.

### Author Declarations

This retrospective, new-user, active-comparator cohort study emulated the target clinical trial to examine the association between DORA exposure and the incidence of synucleinopathies and to replicate the trial. The study was reported according to the Strengthening the Reporting of Observational Studies in Epidemiology (STROBE) reporting guidelines. Data were obtained from the IBM MarketScan Commercial Claims and Encounters and Medicare Supplemental databases (2013 to 2021) (eMethods in Supplement). These databases consist of commercially available, deidentified data that comply with the Health Insurance Portability and Accountability Act (HIPAA) Privacy Rule. Therefore, this study was not considered research involving human participants under applicable regulations and did not require Institutional Review Board approval or informed consent.

