## Supplementary Materials for "Insomnia, Synucleinopathy Risk, and Orexin Antagonist Treatment"

**Michael Howell, MD**

Professor and Vice Chair of Education & Faculty Affairs
Division Director, Sleep Medicine
Department of Neurology, University of Minnesota Medical School
Minneapolis, Minnesota
Email: howel020@umn.edu
Telephone: 612-624-9025

**Bin Zhang, PhD**

Department of Genetics & Genomic Sciences

Department of Pharmacological Sciences

Department of Artificial Intelligence and Human Health

Mount Sinai Center for Transformative Disease Modeling

Icahn Genomics Institute

Icahn School of Medicine at Mount Sinai

1425 Madison Avenue, New York, NY 10029

(O) 212-659-1726 (x81726) (F) 212-659-5507

Email: bin.zhang@mssm.edu

**eMethods**

**Data Sources and Diagnostic Coding**

The MarketScan databases include longitudinal, deidentified administrative health-care claims for more than 100 million commercially insured individuals and Medicare beneficiaries in the United States, including enrollment, inpatient, outpatient, and pharmacy records. Diagnoses were identified using International Classification of Diseases (ICD-9) codes (307.42, 780.50, 780.52, 780.54) and International Classification of Diseases, Tenth Revision (ICD-10) codes (G47.00, G47.9, Z73.819). Prescription claims were linked to insomnia-related indications in the Medication Indication (MEDI) database.

**Comparator Drug Use**

Detailed information on comparator drugs is provided. Extended details on comparator drug use are also included. We chose an active-comparator design to allow the use of non-DORA hypnotics at baseline and throughout the study, reflecting the polypharmacy seen in usual insomnia treatment. Of those who used any other traditional hypnotic, 64·44% of patients in the suvorexant cohort had non-DORA hypnotic claims after the index date, and only 15·28% were entirely exposed-naive to other traditional hypnotics before the index date. This design controls for the potential neuroprotective effects of adding orexin blockade to existing insomnia treatments by allowing this cohort to be compared with an active-comparator group comprising 100% of patients who used non-DORA hypnotics.

**Index and Pseudo-Index Date Assignment**

For each DORA-exposed patient, we calculated the index offset as the number of days between the first insomnia diagnosis and the first sleep medication prescription. Specifically, we set each comparator's pseudo-index date by adding the exact index offset observed for their 1:1-matched DORA-exposed patient to the comparator's first insomnia diagnosis date.

**Propensity Score Matching (PSMATCH) Specifications**

A high-dimensional propensity score matching (PSM) protocol was implemented using the SAS PSMATCH procedure to reduce confounding by indication. Sex reporting was stratified as 'Male' and 'Female' following Sex and Gender Equity in Research guidelines. We ascertained this information from the administrative sex designation in the MarketScan database, which reflects sex assigned at birth as recorded for insurance enrollment and billing purposes. To build this baseline comorbidity profile, we extracted high-frequency (≥ .05%) non-neurological ICD codes from the DORA-exposed population's medical claims history. We used PheMap to map baseline comorbidity profiles into a comprehensive PheCode vector representing 17 high-level clinical domains. We used 1:1 greedy matching in descending order of the logit of the propensity score, drawing from a pool of 11,136 suvorexant-treated patients and 877,484 eligible active controls. To ensure covariate balance, a strict caliper width of 0·19162 was applied to the logit of the propensity score. This process identified 11087 highly matched sets and covered 99·5% of the treated population. A few differences between the total number of matched patients and the number of matched patients in the stratified analyses are noted, as the logistic regression weights differed in the sub-cohort data.

**Clarification of Composite Outcome Frequencies**

The primary composite endpoint was the first recorded diagnosis of Parkinson disease (PD), dementia with Lewy bodies (DLB), or REM sleep behavior disorder (RBD). In the overall propensity score–matched cohort, 106 of 11,087 suvorexant-exposed patients (0.96%) and 195 of 11,087 active comparators (1.76%) experienced the composite outcome. Because propensity score matching was performed separately for individual disease outcomes, phenotype-specific analyses included different matched populations. Consequently, event counts from these analyses should not be summed to calculate the primary composite outcome frequency.

**eTables**

**eTable 1. List of National Drug Codes (NDC)**

| **National Drug Code** | **Generic Name** | **Strength** | **Package Size** | **Therapeutic class** | **Manufacturer** |
| --- | --- | --- | --- | --- | --- |
| 00006000510 | Suvorexant | 5 MG | 10 | Anxiolytic/Sedative/Hypnot NEC | MERCK SHARP & DOHME CORP. |
| 00006000513 | Suvorexant | 5 MG | 3 | Anxiolytic/Sedative/Hypnot NEC | MERCK SHARP & DOHME CORP. |
| 00006000530 | Suvorexant | 5 MG | 30 | Anxiolytic/Sedative/Hypnot NEC | MERCK SHARP & DOHME CORP. |
| 00006003310 | Suvorexant | 10 MG | 10 | Anxiolytic/Sedative/Hypnot NEC | MERCK SHARP & DOHME CORP. |
| 00006003313 | Suvorexant | 10 MG | 3 | Anxiolytic/Sedative/Hypnot NEC | MERCK SHARP & DOHME CORP. |
| 00006003330 | Suvorexant | 10 MG | 30 | Anxiolytic/Sedative/Hypnot NEC | MERCK SHARP & DOHME CORP. |
| 00006032510 | Suvorexant | 15 MG | 10 | Anxiolytic/Sedative/Hypnot NEC | MERCK SHARP & DOHME CORP. |
| 00006032513 | Suvorexant | 15 MG | 3 | Anxiolytic/Sedative/Hypnot NEC | MERCK SHARP & DOHME CORP. |
| 00006032530 | Suvorexant | 15 MG | 30 | Anxiolytic/Sedative/Hypnot NEC | MERCK SHARP & DOHME CORP. |
| 00006033510 | Suvorexant | 20 MG | 10 | Anxiolytic/Sedative/Hypnot NEC | MERCK SHARP & DOHME CORP. |
| 00006033513 | Suvorexant | 20 MG | 3 | Anxiolytic/Sedative/Hypnot NEC | MERCK SHARP & DOHME CORP. |
| 00006033530 | Suvorexant | 20 MG | 30 | Anxiolytic/Sedative/Hypnot NEC | MERCK SHARP & DOHME CORP. |

This table encompasses the different packaging and dosages of the Dora family of drugs.

**eTable 2. Partial List of 7,934 National Drug Codes (NDCs)**

| **National Drug Code** | **Generic Name** | **Strength** | **Package Size** | **Therapeutic Class** | **Manufacturer** |
| --- | --- | --- | --- | --- | --- |
| 00003013350 | Clorazepate Dipotassium | 3·75 MG | 100 | ASH, Benzodiazepines | SQUIBB-MARK |
| 00003013360 | Clorazepate Dipotassium | 3·75 MG | 500 | ASH, Benzodiazepines | SQUIBB-MARK |
| 00003015750 | Clorazepate Dipotassium | 7·5 MG | 100 | ASH, Benzodiazepines | SQUIBB-MARK |
| 00003015760 | Clorazepate Dipotassium | 7·5 MG | 500 | ASH, Benzodiazepines | SQUIBB-MARK |
| 00003015950 | Oxazepam | 30 MG | 100 | ASH, Benzodiazepines | SQUIBB-MARK |
| 00003018550 | Diazepam | 2 MG | 100 | ASH, Benzodiazepines | SQUIBB-MARK |
| 00003018560 | Diazepam | 2 MG | 500 | ASH, Benzodiazepines | SQUIBB-MARK |
| 00003018575 | Diazepam | 2 MG | 1000 | ASH, Benzodiazepines | SQUIBB-MARK |
| 00003023850 | Diazepam | 5 MG | 100 | ASH, Benzodiazepines | SQUIBB-MARK |
| 00003023860 | Diazepam | 5 MG | 500 | ASH, Benzodiazepines | SQUIBB-MARK |
| 00003023875 | Diazepam | 5 MG | 1000 | ASH, Benzodiazepines | SQUIBB-MARK |
| 00003024550 | Diazepam | 10 MG | 100 | ASH, Benzodiazepines | SQUIBB-MARK |
| 00003024560 | Diazepam | 10 MG | 500 | ASH, Benzodiazepines | SQUIBB-MARK |
| 00003024575 | Diazepam | 10 MG | 1000 | ASH, Benzodiazepines | SQUIBB-MARK |
| 00003029850 | Lorazepam | 0·5 MG | 100 | ASH, Benzodiazepines | SQUIBB-MARK |
| 00003029860 | Lorazepam | 0·5 MG | 500 | ASH, Benzodiazepines | SQUIBB-MARK |
| 00003029875 | Lorazepam | 0·5 MG | 1000 | ASH, Benzodiazepines | SQUIBB-MARK |
| 00003040850 | Lorazepam | 1 MG | 100 | ASH, Benzodiazepines | SQUIBB-MARK |
| 00003040860 | Lorazepam | 1 MG | 500 | ASH, Benzodiazepines | SQUIBB-MARK |
| 00003040875 | Lorazepam | 1 MG | 1000 | ASH, Benzodiazepines | SQUIBB-MARK |
| 00003048750 | Lorazepam | 2 MG | 100 | ASH, Benzodiazepines | SQUIBB-MARK |
| 00003048760 | Lorazepam | 2 MG | 500 | ASH, Benzodiazepines | SQUIBB-MARK |
| 00003048775 | Lorazepam | 2 MG | 1000 | ASH, Benzodiazepines | SQUIBB-MARK |
| 00003057450 | Oxazepam | 10 MG | 100 | ASH, Benzodiazepines | SQUIBB-MARK |

This table encompasses the different packaging and dosages of Benzodiazepines.

**eTable 3. Partial List of 1,267 National Drug Codes (NDC)**

| **National Drug Code** | **Generic Name** | **Strength** | **Package Size** | **Therapeutic Class** | **Manufacturer** |
| --- | --- | --- | --- | --- | --- |
| 00008092581 | Zaleplon | 5 MG | 100 | Anxiolytic/Sedative/Hypnot NEC | MONARCH PHARMACEUTICALS |
| 00008092681 | Zaleplon | 10 MG | 100 | Anxiolytic/Sedative/Hypnot NEC | MONARCH PHARMACEUTICALS |
| 00024540110 | Zolpidem Tartrate | 5 MG | 30 | Anxiolytic/Sedative/Hypnot NEC | SANOFI-AVENTIS U.S. LLC |
| 00024540131 | Zolpidem Tartrate | 5 MG | 100 | Anxiolytic/Sedative/Hypnot NEC | SANOFI-AVENTIS U.S. LLC |
| 00024540134 | Zolpidem Tartrate | 5 MG | 100 | Anxiolytic/Sedative/Hypnot NEC | SANOFI-AVENTIS U.S. LLC |
| 00024540150 | Zolpidem Tartrate | 5 MG | 500 | Anxiolytic/Sedative/Hypnot NEC | SANOFI-AVENTIS U.S. LLC |
| 00024542110 | Zolpidem Tartrate | 10 MG | 30 | Anxiolytic/Sedative/Hypnot NEC | SANOFI-SYNTHELABO INC. |
| 00024542131 | Zolpidem Tartrate | 10 MG | 100 | Anxiolytic/Sedative/Hypnot NEC | SANOFI-AVENTIS U.S. LLC |
| 00024542134 | Zolpidem Tartrate | 10 MG | 100 | Anxiolytic/Sedative/Hypnot NEC | SANOFI-AVENTIS U.S. LLC |
| 00024542150 | Zolpidem Tartrate | 10 MG | 500 | Anxiolytic/Sedative/Hypnot NEC | SANOFI-AVENTIS U.S. LLC |
| 00024550110 | Zolpidem Tartrate | 6·25 MG | 30 | Anxiolytic/Sedative/Hypnot NEC | SANOFI-AVENTIS U.S. LLC |
| 00024550131 | Zolpidem Tartrate | 6·25 MG | 100 | Anxiolytic/Sedative/Hypnot NEC | SANOFI-AVENTIS U.S. LLC |
| 00024550134 | Zolpidem Tartrate | 6·25 MG | 100 | Anxiolytic/Sedative/Hypnot NEC | SANOFI-AVENTIS U.S. LLC |
| 00024550150 | Zolpidem Tartrate | 6·25 MG | 500 | Anxiolytic/Sedative/Hypnot NEC | SANOFI-AVENTIS U.S. LLC |
| 00024552110 | Zolpidem Tartrate | 12·5 MG | 30 | Anxiolytic/Sedative/Hypnot NEC | SANOFI-AVENTIS U.S. LLC |
| 00024552131 | Zolpidem Tartrate | 12·5 MG | 100 | Anxiolytic/Sedative/Hypnot NEC | SANOFI-AVENTIS U.S. LLC |
| 00024552134 | Zolpidem Tartrate | 12·5 MG | 100 | Anxiolytic/Sedative/Hypnot NEC | SANOFI-AVENTIS U.S. LLC |
| 00024552150 | Zolpidem Tartrate | 12·5 MG | 500 | Anxiolytic/Sedative/Hypnot NEC | SANOFI-AVENTIS U.S. LLC |
| 00025540131 | Zolpidem Tartrate | 5 MG | 100 | Anxiolytic/Sedative/Hypnot NEC | SANOFI-SYNTHELABO INC. |
| 00025540134 | Zolpidem Tartrate | 5 MG | 100 | Anxiolytic/Sedative/Hypnot NEC | SANOFI-SYNTHELABO INC. |
| 00025542130 | Zolpidem Tartrate | 10 MG | 30 | Anxiolytic/Sedative/Hypnot NEC | SEARLE, G.D., & CO. |
| 00025542131 | Zolpidem Tartrate | 10 MG | 100 | Anxiolytic/Sedative/Hypnot NEC | SANOFI-SYNTHELABO INC. |

This table encompasses the different packaging and dosages of Z-Drugs.

**eTable 4. Association Between Suvorexant Exposure and Synucleinopathy (Age 45–120 Years).**

| **Suvorexant Exposure, N (%)** | **Without Synucleinopathy, n (%)** | **With Synucleinopathy, n (%)** |
| --- | --- | --- |
| Without Suvorexant | 10,892 (98.24) | 195 (1.76) |
| With Suvorexant | 10,981 (99.04) | 106 (0.96) |
| Total | 21,873 | 301 |

Data are presented as numbers (percentages). The matched cohort included 11,087 suvorexant-exposed individuals and 11,087 nonexposed individuals aged 45 to 120 years. Synucleinopathy occurred in 106 (0.96%) suvorexant-exposed individuals and 195 (1.76%) nonexposed individuals (P < .001). Percentages were calculated within each exposure group.

**eTable 5. Association of Suvorexant Exposure with Synucleinopathy Incidence by Sex and Age Group.**

| **Sex** | **Age group** | **Suvorexant** | **Without synucleinopathy n (%)** | **With synucleinopathy n (%)** | **Total** | ***P* value** |
| --- | --- | --- | --- | --- | --- | --- |
| Male | 45–120 | No | 3894 (97.64) | 94 (2.36) | 3988 | <.001 |
| Male | 45–120 | Yes | 3941(98.82) | 47 (1.18) | 3988 |  |
| Male | 45–55 | No | 1834 (99.24) | 14 (0.76) | 1848 | .20 |
| Male | 45–55 | Yes | 1840 (99.57) | 8 (0.43) | 1848 |  |
| Male | 56–65 | No | 1543 (98.28) | 27 (1.72) | 1570 | .23 |
| Male | 56–65 | Yes | 1551 (98.79) | 19 (1.21) | 1570 |  |
| Male | 66–120 | No | 532 (91.72) | 48 (8.28) | 580 | <.001 |
| Male | 66–120 | Yes | 559 (96.38) | 21 (3.62) | 580 |  |
| Female | 45–120 | No | 6996 (98.56) | 102 (1.44) | 7098 | <.001 |
| Female | 45–120 | Yes | 7038 (99.15) | 60 (0.85) | 7098 |  |
| Female | 45–55 | No | 3754 (99.63) | 14 (0.37) | 3768 | .48 |
| Female | 45–55 | Yes | 3750 (99.52) | 18 (0.48) | 3768 |  |
| Female | 56–65 | No | 2480 (98.88) | 28 (1.12) | 2508 | .25 |
| Female | 56–65 | Yes | 2488 (99.20) | 20 (0.80) | 2508 |  |
| Female | 66–120 | No | 765 (91.95) | 67 (8.05) | 832 | <.001 |
| Female | 66–120 | Yes | 810 (97.36) | 22 (2.64) | 832 |  |

Counts and row percentages of participants with and without synucleinopathy are presented by suvorexant exposure status and stratified by sex and age group. p-values compare synucleinopathy incidence between participants with and without suvorexant exposure within each age stratum. Note: Because propensity score matching was calculated separately for each age and sex stratum to ensure maximum covariate balance, the sum of the stratified sub-cohorts differs slightly from that of the overall matched cohort.

**eTable 6. Synucleinopathy Incidence between suvorexant-exposed and non-exposed groups, broken down by disease.**

| **Outcome,**  **Age: 45–120 years old** | **Suvorexant Exposure** | **No Event, No. (%)** | **Event No. (%)** | **Total** | **p Value** |
| --- | --- | --- | --- | --- | --- |
| Parkinson disease | No | 10,950 (98.63) | 152 (1.37) | 11,102 | <.001 |
|  | Yes | 11,015 (99.22) | 87 (0.78) | 11,102 |  |
| REM sleep behavior disorder | No | 11,238 (99.73) | 30 (0.27) | 11,268 | .21 |
|  | Yes | 11,247 (99.81) | 21 (0.19) | 11,268 |  |
| Dementia with Lewy bodies | No | 11,273 (99.93) | 8 (0.07) | 11,281 | .64 |
|  | Yes | 11,271 (99.91) | 10 (0.09) | 11,281 |  |

Parkinson disease accounted for the majority of the overall synucleinopathy outcome and showed a significantly lower incidence among suvorexant-exposed individuals (*P*<.001). REM sleep behavior disorder was less common with suvorexant exposure, and dementia with Lewy bodies was no better; neither finding was statistically significant. Note: Because propensity scores have been recalculated for each individual disease phenotype to ensure optimal covariate balance, the number of matched participants in these sub-analyses varies slightly from that of the overall composite cohort.

**eTable 7. Negative Binomial Regression (Relative Risk).**

| **Condition** | **Rate Ratios (Mean Estimate)** | **95% Confidence Limits (Lower - Upper)** | **Standard Error** | **Chi-Square** | ***P* value (Pr > ChiSq)** |
| --- | --- | --- | --- | --- | --- |
| Parkinson disease | 1.03 | 1.01 – 1.05 | 0.01 | 7.36 | .007 |
| Dementia with Lewy Bodies | 1.07 | 1.00 – 1.13 | 0.03 | 3.79 | .050 |
| REM Sleep Behavior Disorder | 1.04 | 0.96 – 1.12 | 0.04 | 0.97 | .32 |

This table presents the Relative Risks (RR) representing the change in onset delay days for DORA-associated neurodegenerative conditions, based on pre-onset prescription counts. The RR is derived from a negative binomial regression modeling onset delay (in days) as the dependent variable.

**eFigures**

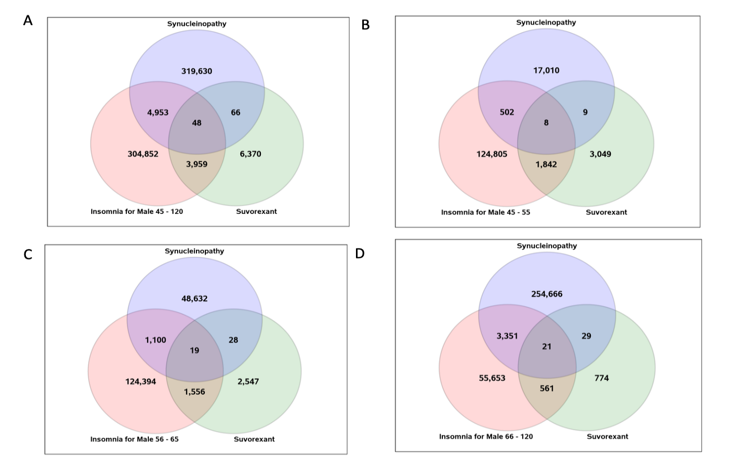

**F**

**E**

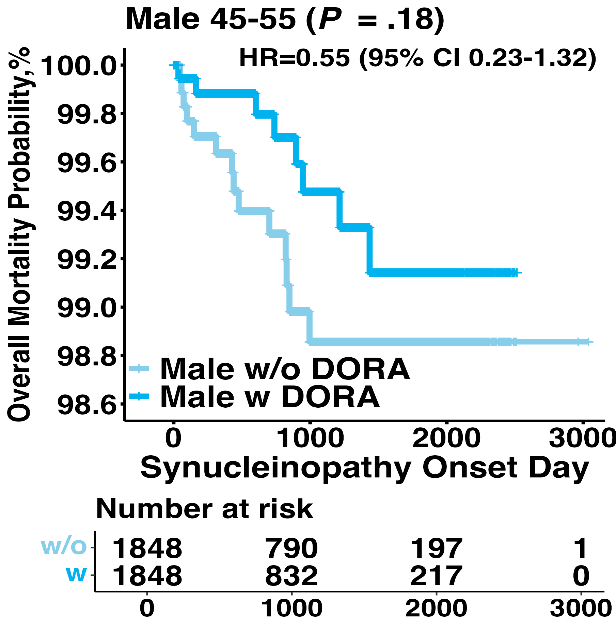

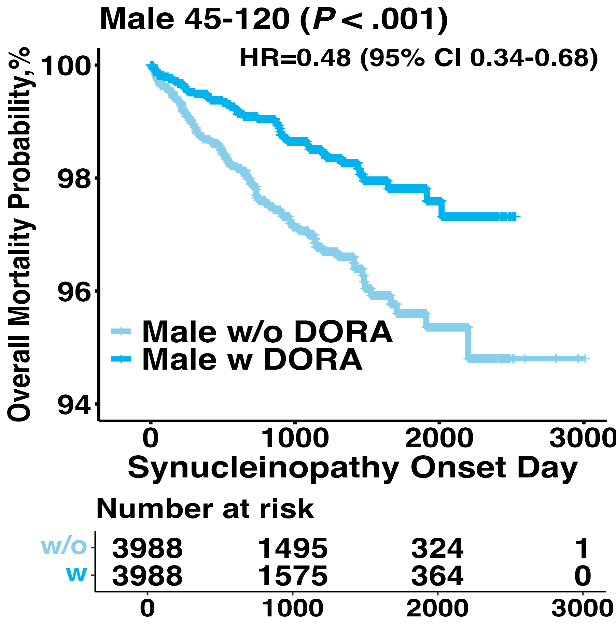

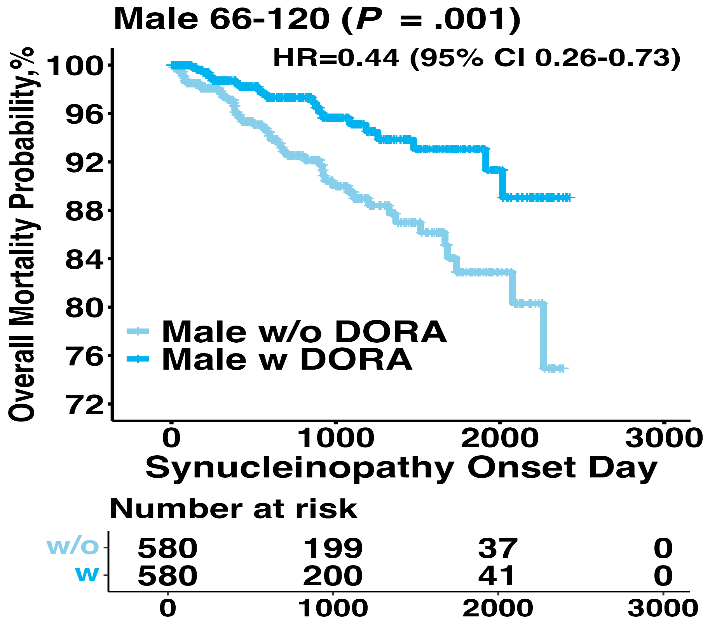

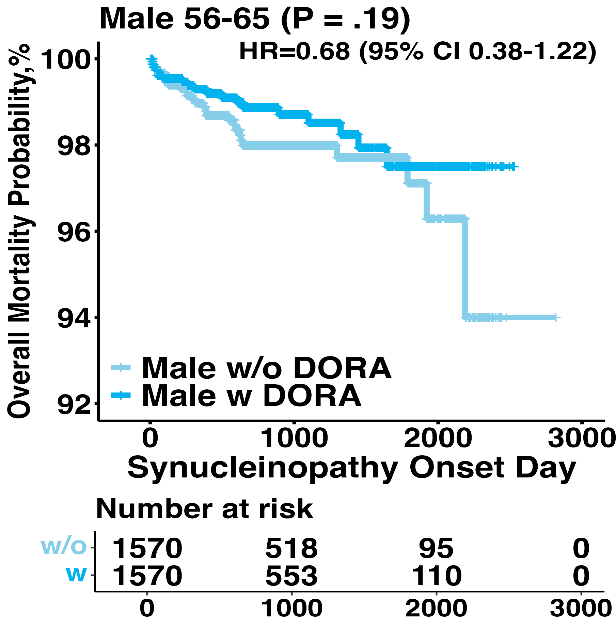

**G**

**H**

**eFigure 1. Age-Stratified Synucleinopathy-Free Survival Among Male Participants by Suvorexant Exposure.** Panels A–D show Venn diagrams illustrating the overlap between insomnia, suvorexant exposure, and synucleinopathy diagnoses in the source population before propensity score matching. Panels E–H show Kaplan–Meier curves comparing suvorexant-exposed and non-DORA comparator groups among males aged 45–120 years (E), 45–55 years (F), 56–65 years (G), and 66–120 years (H). The outcome was the first recorded diagnosis of Parkinson disease, dementia with Lewy bodies, or REM sleep behavior disorder. Hazard ratios (HRs) and 95% confidence intervals (CIs) are displayed within the corresponding panels. P values were calculated using log-rank tests. Numbers at risk are presented below each survival curve. Abbreviations: DORA, Dual Orexin Receptor Antagonists; w, with; w/o, without

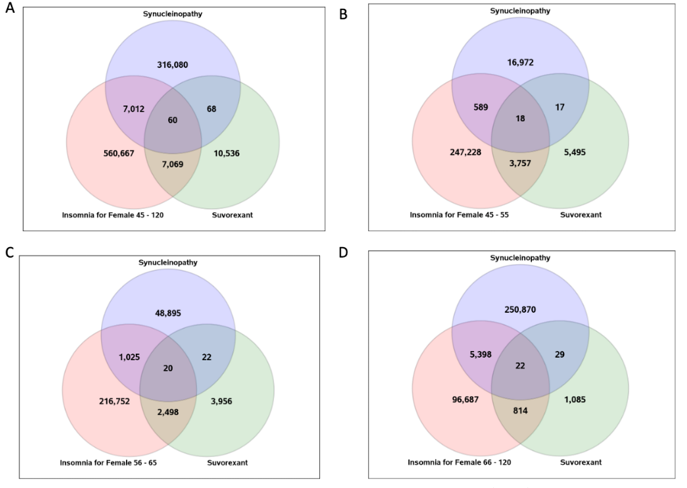

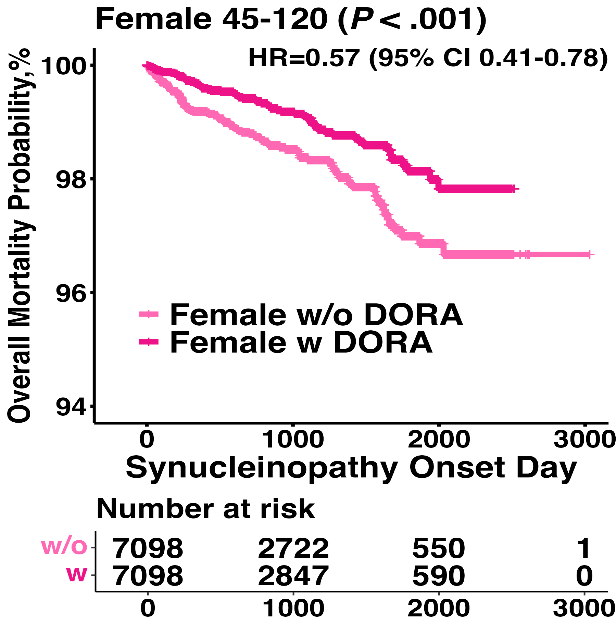

**F**

**E**

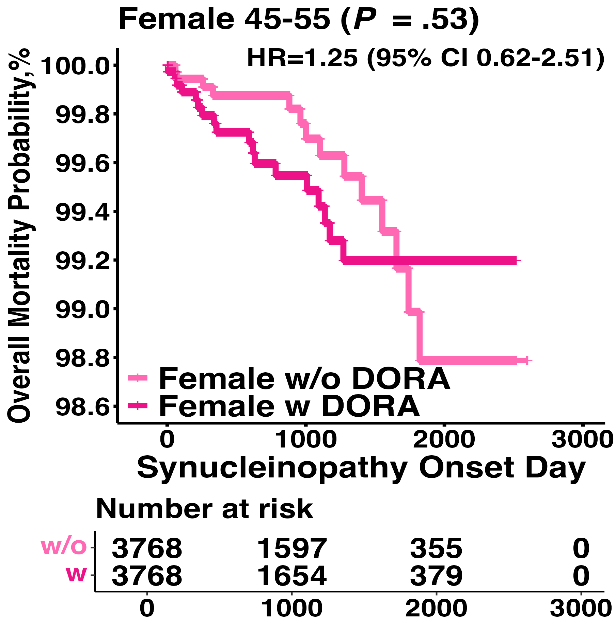

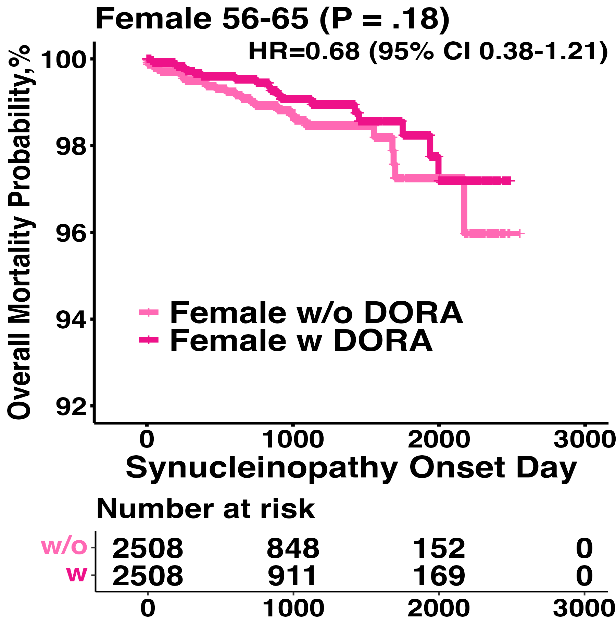

**G**

**H**

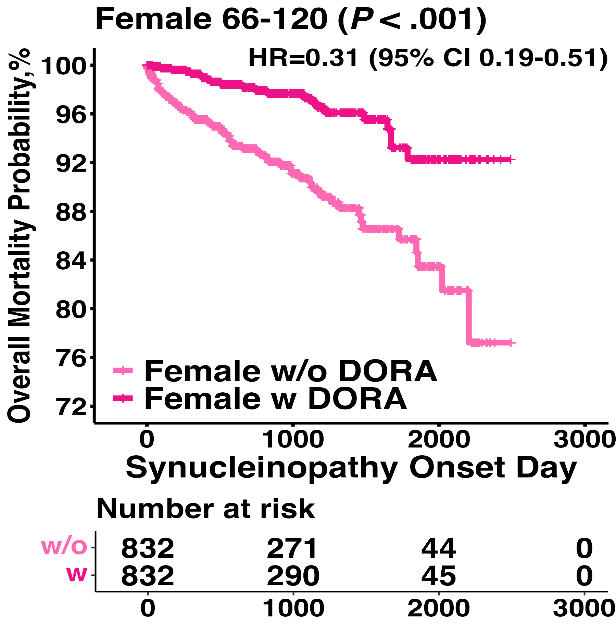

**eFigure 2. Age-Stratified Synucleinopathy-Free Survival Among Female Participants by Suvorexant Exposure.** Panels A–D show Venn diagrams illustrating the overlap between insomnia, suvorexant exposure, and synucleinopathy diagnoses in the source population before propensity score matching. Panels E–H show Kaplan–Meier curves comparing suvorexant-exposed and non-DORA comparator groups among females aged 45–120 years (E), 45–55 years (F), 56–65 years (G), and 66–120 years (H). The outcome was the first recorded diagnosis of Parkinson disease, dementia with Lewy bodies, or REM sleep behavior disorder. Hazard ratios and 95% confidence intervals are displayed within the corresponding panels. P values were calculated using log-rank tests. Numbers at risk are presented below each survival curve. Abbreviations: DORA, Dual Orexin Receptor Antagonists; w, with; w/o, without

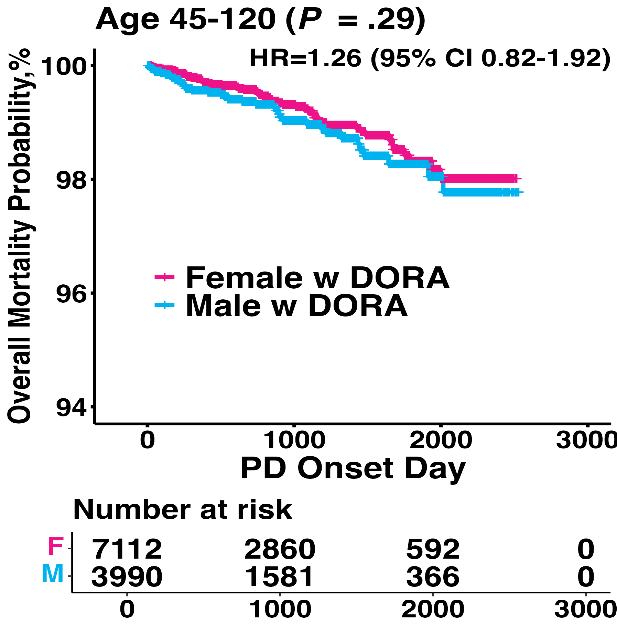

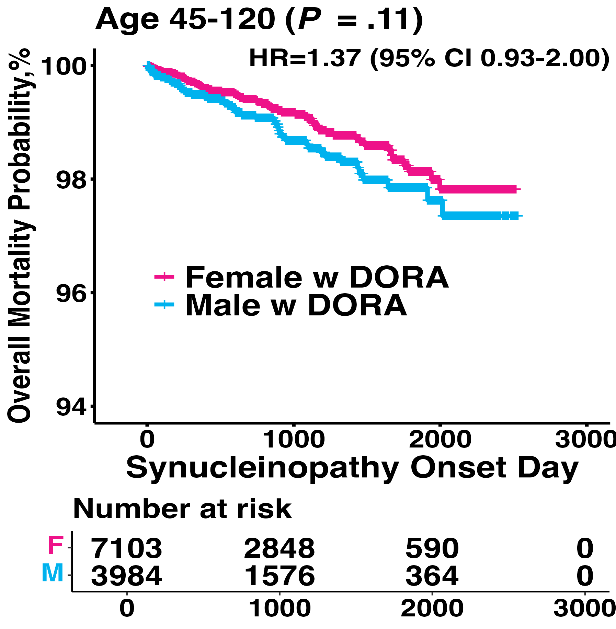

**B**

**A**

**D**

**C**

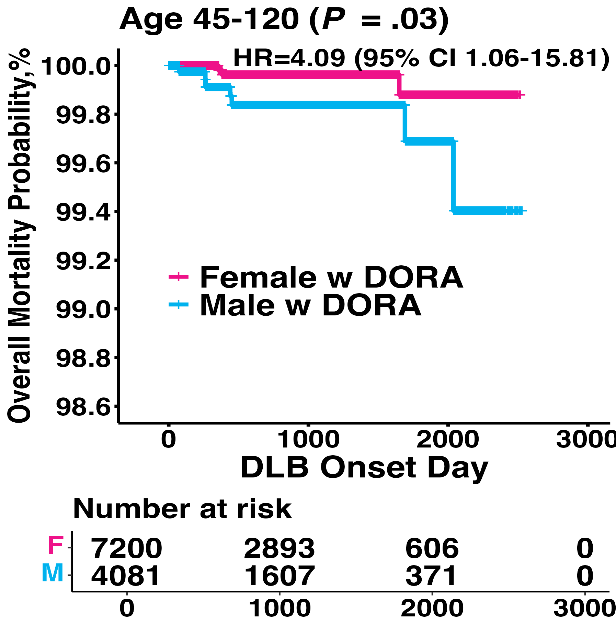

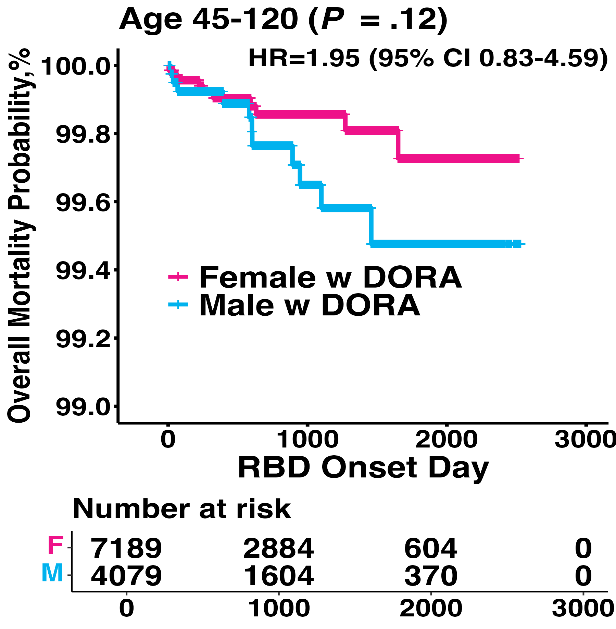

**eFigure 3. Comparing Onset delay for the DORA exposure group between sexes.**

A. Composite Synucleinopathy shows that although the Female DORA exposure group has a later onset, the difference is not statistically significant.
B. Parkinson disease, the largest subpopulation, shows no significant difference between sexes.
C. The REM Sleep Behavior Disorder group shows a similar pattern: the female DORA exposure group has a longer delay in onset, but the difference is not statistically significant.
D. Dementia with Lewy Bodies, the smallest subpopulation with the least data, shows that the female exposure group has an advantage over the male exposure group.

Abbreviations: DORA, Dual Orexin Receptor Antagonists; w, with

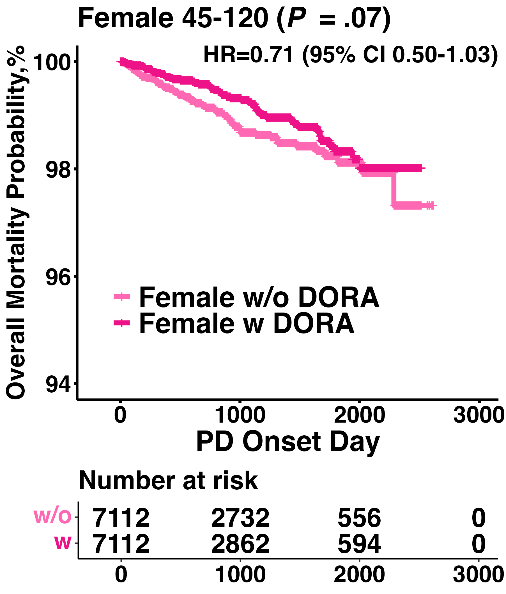

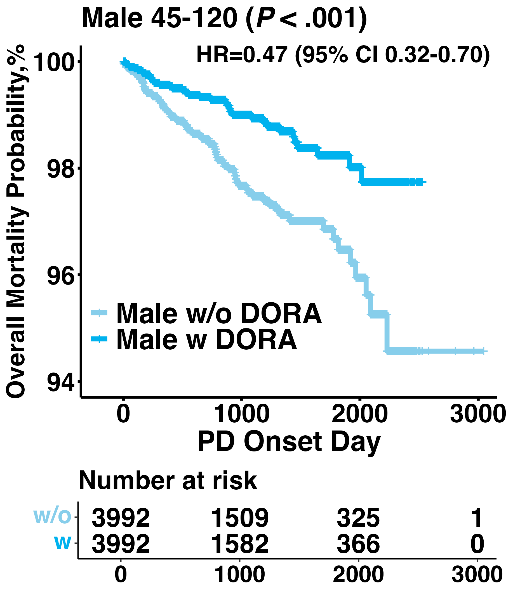

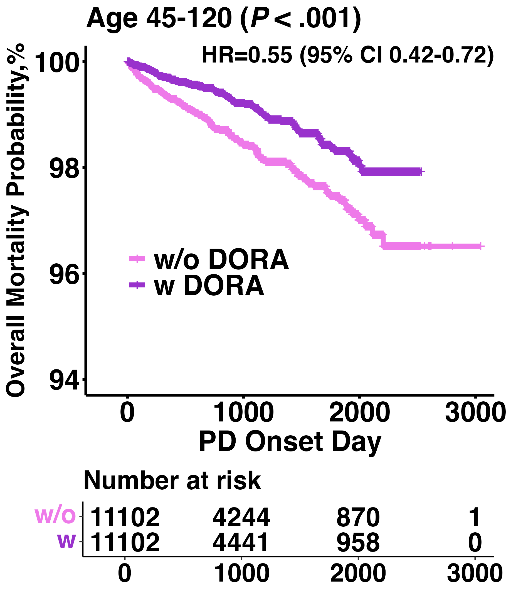

A. **Parkinson disease**
B. **REM Sleep Behavior Disorder**

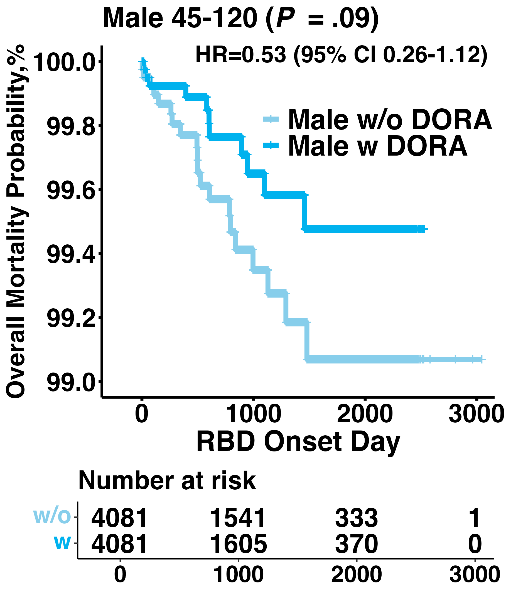

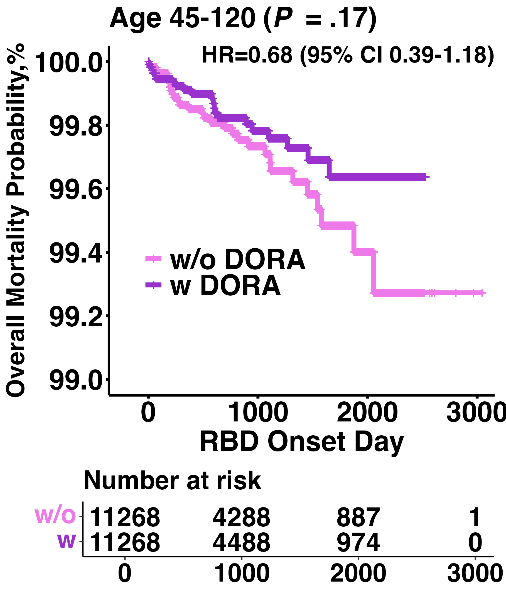

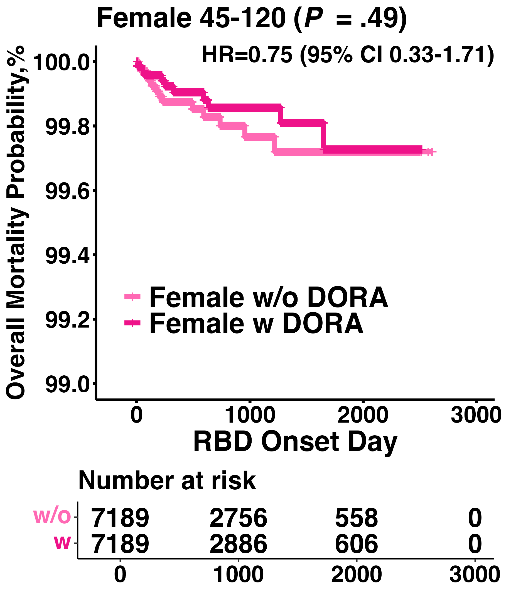

C. **Dementia with Lewy Bodies**

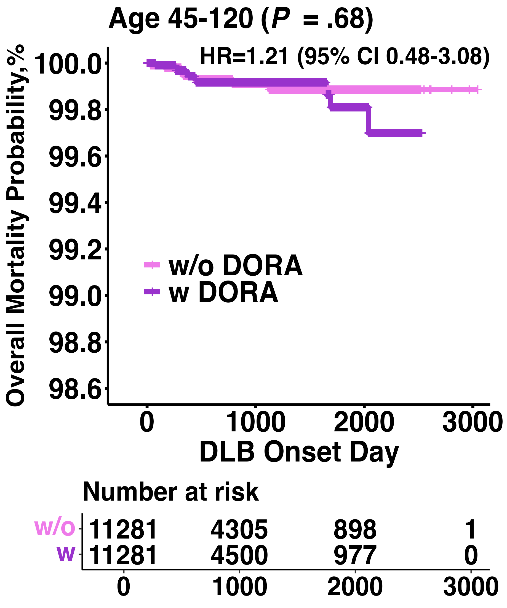

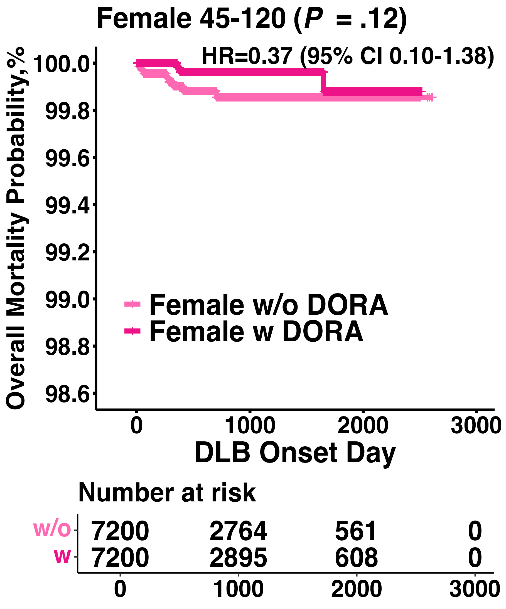

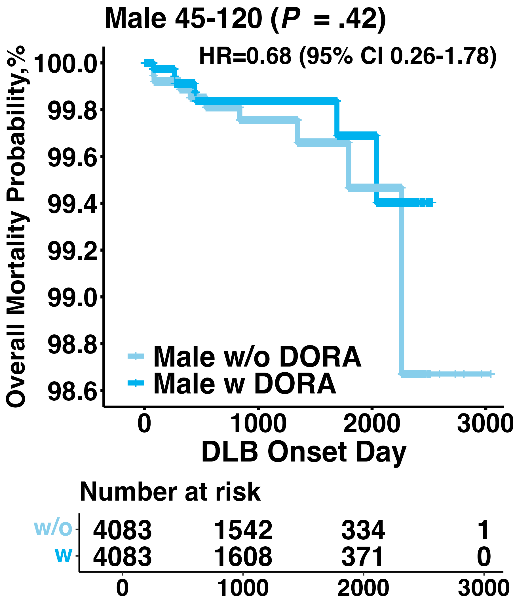

**eFigure 4.** **Kaplan-Meier Survival Curves for Each Individual Outcome**; **Panel A:** Parkinson disease survival (Log-rank *P*<.001); **Panel B:** REM Sleep Behavior Disorder survival (Log-rank *P*=.17); **Panel C:** Dementia with Lewy Bodies survival (Log-rank *P*=.68). Stratified analyses indicated that sex assigned at birth did not significantly modify the associations across all conditions. Abbreviations: DORA, Dual Orexin Receptor Antagonists; w, with; w/o, without

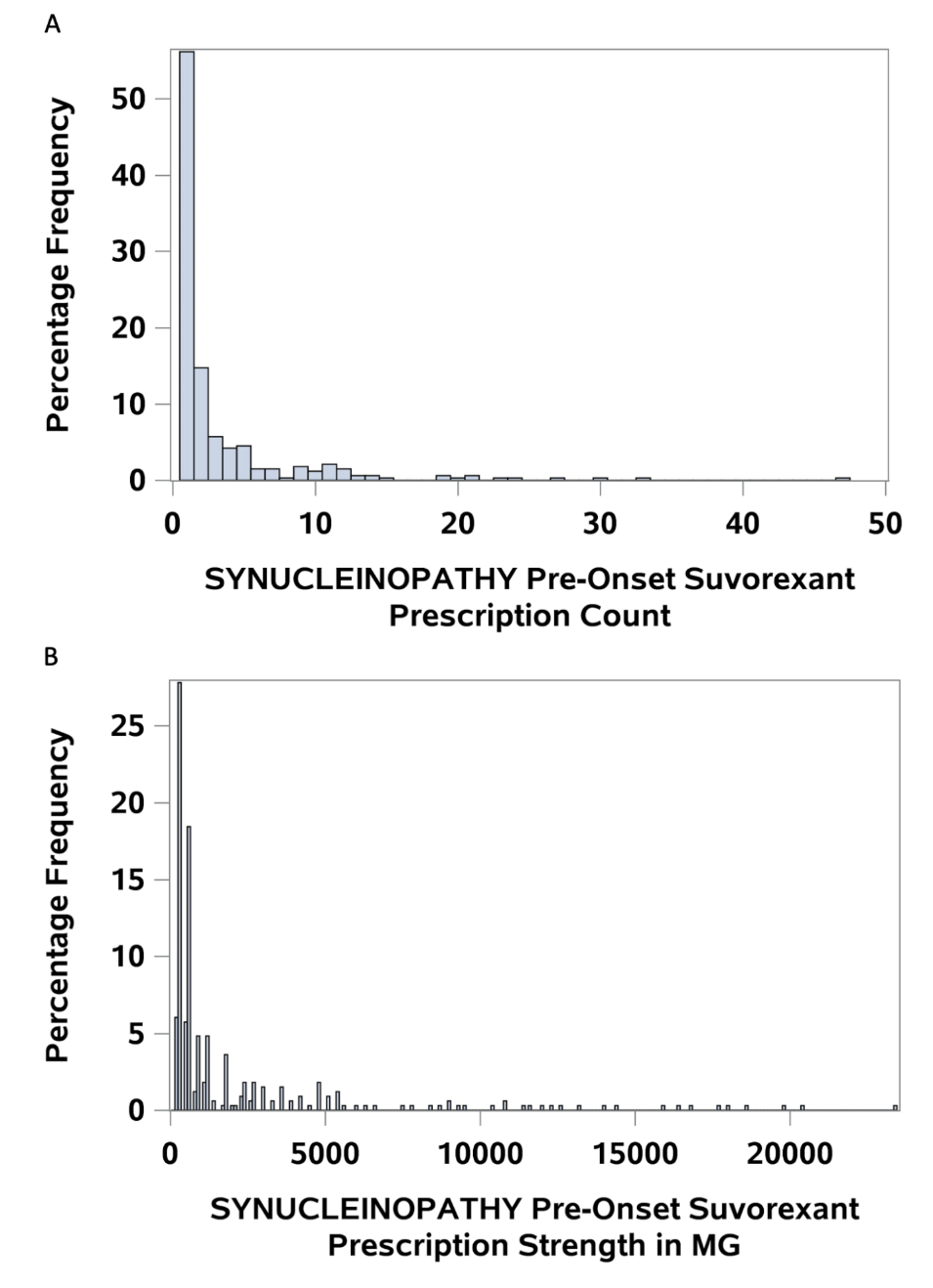

**eFigure 5. Distributions of DORA Prescription Frequency and Cumulative Dosage Prior to Synucleinopathy Onset. (A)** Record of the number of prescription fills, showing a right-skewed distribution in which most patients filled fewer than three prescriptions. **(B)** Record of the total milligram dose, also right-skewed and concentrated at lower dosages. Prescription claims were used as proxies for treatment exposure and persistence but did not establish medication adherence or actual consumption. DORA, dual orexin receptor antagonist; MG, milligram.

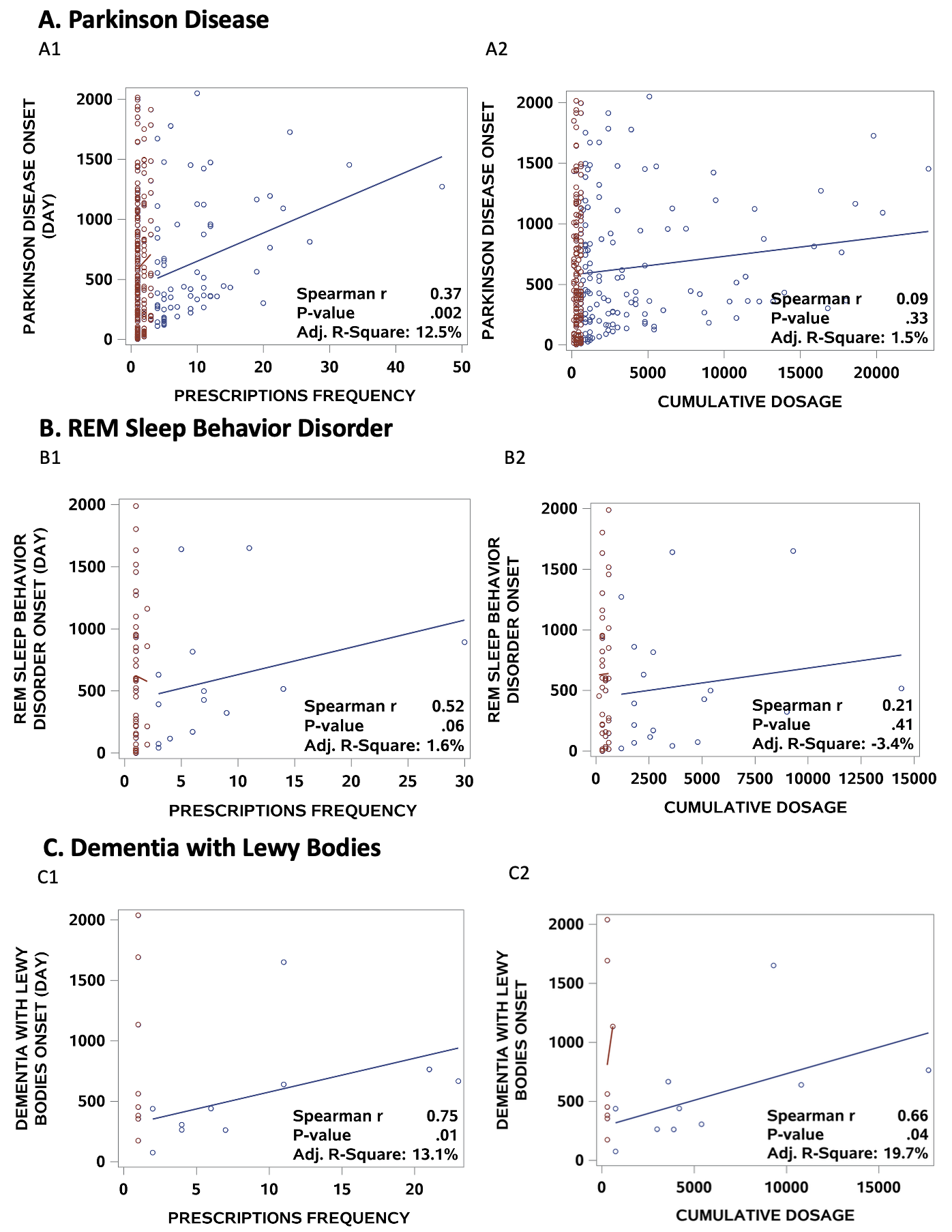

**eFigure 6.**

**Treatment Persistence and Cumulative Exposure Associations.** Scatter plots show the association between total cumulative DORA dose and disease onset delay. The pattern mirrors the composite analysis and is analyzed separately for Parkinson disease (**Panel A**), REM Sleep Behavior Disorder (**Panel B**), and Lewy Body Dementia (**Panel C**).

Association between Suvorexant exposure and onset delay, stratified by disease.

**Frequency of fill response across individual synucleinopathies A1, B1, C1.** Scatter plots show the association between the frequency of DORA fills (adherence) and disease onset delay. The positive correlation indicates that consistent treatment coverage is associated with a greater delay in the onset of Parkinson disease (**A1**) and REM Sleep Behavior Disorder (**B1**), while Lewy Body Dementia (**C1**) shows a similar delay in onset with prescription dosage.

**Total cumulative milligram dose and onset delay across individual synucleinopathies A2, B2, C2.** Scatter plots show the association between total cumulative DORA dose and disease onset delay. The pattern mirrors the composite analysis, which was conducted separately for Parkinson disease (**A2**), REM Sleep Behavior Disorder (**B2**), and Lewy Body Dementia (**C2**), and shows a delay similar to the frequency of DORA fills.

Abbreviations: DORA, dual orexin receptor antagonist. RBD, REM behavior disorder**.** MG, milligram
